# The prevalence of tuberculosis among small-scale miners in Tanzania and its association with silica exposure: a cross-sectional study

**DOI:** 10.64898/2026.12.22.26371204

**Authors:** Patrick Howlett, Bibie Said, Emmanuel Mwanga, Idd Godfrey, Alexander Mbuya, David Rees, Paul Cullinan, Onn Min Kon, Johanna Feary, Stellah George Mpagama

## Abstract

**Background:** Tuberculosis (TB) is common among small-scale miners. Most studies of silica and TB adjust for silicosis as a confounder. However, from a causal perspective it is more appropriate as a mediator. We estimate TB prevalence among small-scale miners and ex-miners in Tanzania, model its association with duration and cumulative silica exposure, quantify the proportion mediated by silicosis, and describe treatment outcomes.

**Methods:** We undertook a cross-sectional study in Mererani between March and June 2024. Using previously published inverse probability weights, we estimated weighted and unweighted TB prevalences. Logistic regression modelled the association between TB and years of work, including the proportion mediated by silicosis and the effect of reported water suppression. Twelve-month TB outcomes were recorded using WHO definitions.

**Results:** Among miners, unweighted and weighted prevalences of microbiologically confirmed TB were 3.8% (95% CI 2.7%, 5.0%) and 4.5% (95% CI 3.1%, 6.0%), respectively. Among ex-miners and community members, unweighted prevalences were 15.1% (95% CI 7.8%, 22.3%) and 1.6% (95% CI 0.0%, 3.7%), respectively. Compared with 0 to 4 years, miners with ≥5 years of work had 2 to 3-fold higher odds of microbiological TB, though all confidence intervals included one. Mediation by silicosis was modest but increased with years of work (4.0% for 5 to 9 years; 13.6% for ≥20 years). Reported water suppression was associated with lower TB risk among miners without silicosis. One-year mortality among TB cases was high (10/66, 15%).

**Conclusions:** Despite limitations, including diagnostic misclassification, TB was common among miners and ex-miners, increased rapidly after starting work and was predominantly a direct effect of silica exposure rather than mediated by silicosis. Mortality was high; reasons for this are unclear. Among miners without silicosis, water suppression was associated with a reduction in TB and is targetable in a clinical trial.

## Introduction

In 2025, 1.1 million people died globally from tuberculosis (TB), more than any other infectious disease. There are an estimated 50 million small-scale miners globally, of whom 1.5 million work in Tanzania [1]. Among small-scale miners globally, microbiological prevalence of TB ranges from 2 to 6% [2]. Silicosis is an incurable fibrotic lung disease caused by exposure to respirable crystalline silica (RCS) [3]. Individuals with silicosis have a four-fold increase in pulmonary TB risk compared to those exposed to silica or with no silica exposure, with a dose–response relationship according to silicosis severity [4].

Despite centuries of research on silica and TB, several questions remain. First, specific to small-scale miner populations, studies with robust sampling methods or which assess representativeness are lacking. Second, in analyses of the relationship between silica exposure and TB, silicosis has been considered a confounder [5–9] or stratification variable [10]. Causal inference has provided novel epidemiological insights [11]. From a causal perspective, as silica can be considered the only cause of silicosis, which in turn increases the risk of TB, silicosis should not be treated as a confounder. A more appropriate anlaysis treats silicosis as a mediator, asking the question: What proportion of the effect of cumulative silica exposure on TB risk is mediated by silicosis compared to cumulative silica exposure alone? In this structural relationship (represented in Figure 1), the “direct effect” of the exposure (cumulative silica exposure) on the outcome (TB) is the effect not facilitated via any mediator (silicosis) on the pathway. The “indirect effect” occurs only via the mediator. The “total effect” is the combination of the two [12].

**Figure 1.**
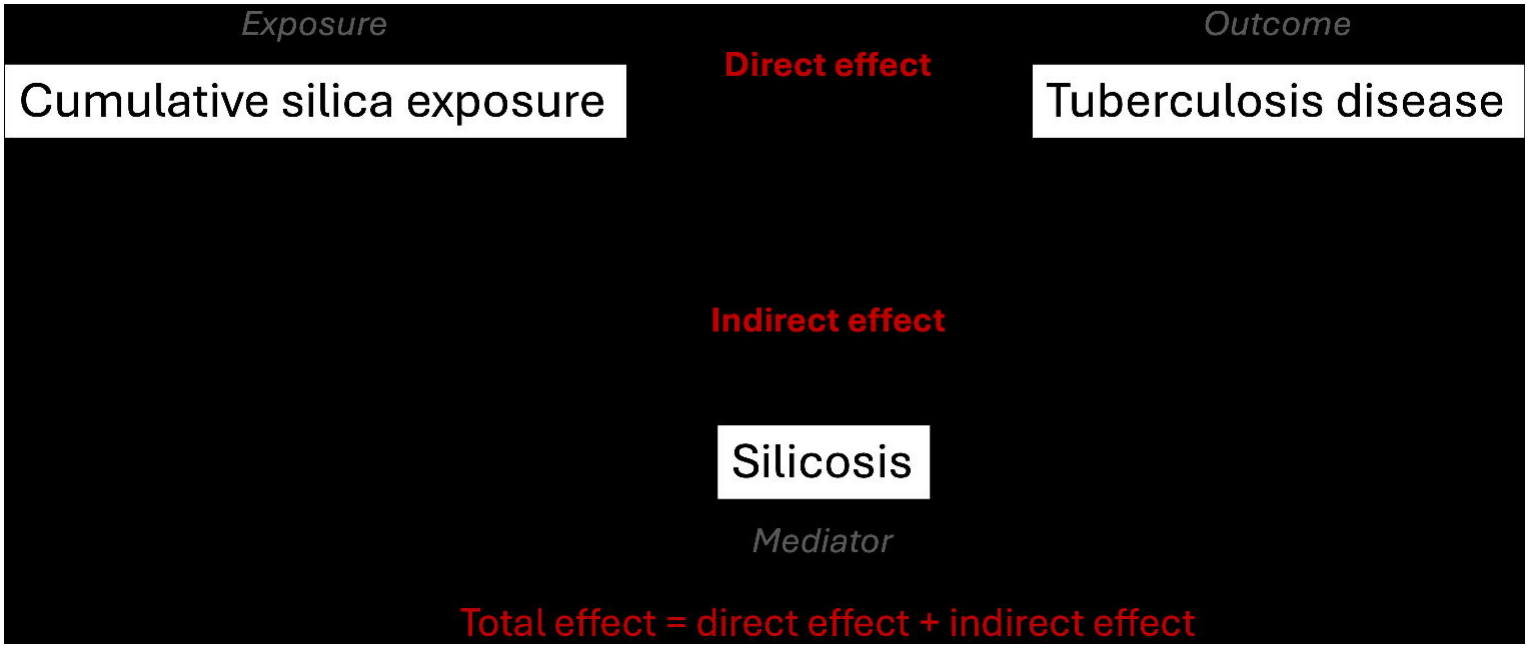
Simplified directed acyclic diagram of the relationship between cumulative silica exposure, silicosis and TB

Third, no study has assessed TB risk according to estimated cumulative *silica* exposure. Among South African gold miners, the TB rate ratio increased by 1.07 per mg/m^3^-year of *dust* exposure, independent of silicosis [5]. Other studies adjusting for silicosis report increasing TB incidence and mortality with duration of silica exposure [6,10] and in underground compared to surface roles [7]. Other factors that are considered to increase TB risk among miners included acute or accelerated silicosis [13,14], previous TB [15] and HIV, which is considered to act multiplicatively [7].

Fourth, TB outcomes among silica-exposed individuals are not well described. Two recent systematic reviews have suggested worse TB outcomes among silica exposed and silicosis groups, compared to unexposed. However, the few available studies mainly contained low quality data with high loss to follow up [16,17]. The most comprehensive study found both HIV and silicosis independently increased TB-associated mortality among South African gold miners [18]. The only study among small-scale miners reported 87% (180/208) were treated successfully, with no increased risk of unfavourable outcomes in those with silicosis [19].

TB may be both over- and under-diagnosed in the presence of silicosis [20]. Conversely, silicosis may be missed or incorrectly diagnosed in the presence of TB [21]. Focusing analyses on microbiological TB reduces power and may miss less severe phenotypes but is the most pragmatic option.

In this study, we use data from a study of small-scale miners in Mererani, northern Tanzania to estimate TB prevalence using previously published inverse probability weights [22]; associate TB risk with years of work and cumulative silica exposure; estimate the proportion of this association mediated by silicosis; and describe TB treatment outcomes using WHO definitions.

## Methods

### Study design and participants

We undertook a cross-sectional study, with follow up of TB outcomes. In brief, miners, ex-miners and community members were enrolled during a screening exercise at the Mererani mines (11^th^–24^th^ March 2024), with a further 59 miners enrolled from 14th–16^th^ June 2024 at Kibong’oto Infectious Diseases Hospital (KIDH; now Tanzania Infectious Diseases Institute [TIDI]). Consenting participants completed a questionnaire, CXR, sputum TB testing, HIV testing and point-of-care finger-prick CRP testing (NADAL® CRP Quant test with the Colibri® reader; nal von minden GmbH, Germany). Detailed methods are in a separate publication [22].

Due to the challenge of making a clinical diagnosis of TB, we adapted our published protocol (Clinical Trials ID: NCT06403800) to include a second sputum sample (obtained between 4th–29^th^ July 2024) among symptomatic participants with high-risk imaging – as reviewed by two doctors (PH and IG) – who had initially screened negative for microbiological and clinical TB. Treatment was started if Xpert Ultra was positive or, if negative or unavailable, a high index of clinical suspicion remained.

TB outcomes were assessed by telephone or in-person between 13th May–21st June 2024 for participants diagnosed at initial screening, and by telephone (24th March–6th May 2025) for all participants.

### TB definitions

#### Microbiological TB

Any Mycobacterium tuberculosis complex (MTB) identified by MGIT liquid sputum culture and subsequently confirmed by Ziehl–Neelsen staining and SD Bioline TB Ag MPT64 assay (Abbott Diagnostics, USA), or by any positive sputum Xpert MTB/RIF Ultra result (Cepheid, USA) (hereafter referred to as “Xpert”). “Trace” results were positive if previous TB treatment was completed ≥2 years earlier and recent symptoms and/or compatible radiology were present. For mine samples, 4:1 pooling of sputum, followed by individualised confirmation, was performed. For samples taken at TIDI during screening (14th–16^th^ June 2024) and follow up sampling, individualised samples were taken.

#### Clinical TB

Cases where microbiological tests were negative or absent and a diagnosis of TB, based on compatible symptoms and/or CXR imaging, was made by one of the study doctors.

#### Active TB

The combination of clinical TB and microbiological diagnoses of TB, equivalent to a clinical reference standard [23].

All miners and ex-miners were asked to provide sputum samples. Community members with a clinical indication including symptoms or imaging changes were asked to provide sputum. Those not meeting criteria for microbiological or clinical TB were defined as not having TB.

### TB outcomes

Treatment outcomes were aligned and compared with 2024 WHO treatment outcomes [24] as presented in 2026 Global TB report [25]. We defined favourable/successful outcome to be:

### Treatment Completed

Completed treatment with symptomatic response. As bacteriological conversion was not assessed programmatically, treatment completed was equal to treatment success/favourable outcome.

Unfavourable outcomes were either:

### Lost to Follow-Up

Did not begin treatment or stopped for a continuous period of at least two months

### Death

Death from any cause, reported by the facility and/or confirmed by next of kin, after diagnosis, during treatment or (in a departure from the WHO definition which is restricted to on treatment only) in the 6 months after treatment completion. A short description of the circumstances was requested.

## Statistical methods

We calculated unweighted and weighted prevalences of microbiological and clinical TB among miners, ex-miners and community members using inverse probability weights and bootstrapped confidence intervals, using previously described methods [22].

Microbiological TB was the primary outcome. Our causal model (Figure 2) excluded dust zone, given its lack of effect in the silicosis model [22] and the limited number of outcomes. We performed univariable analysis for ex-miners and present descriptive statistics only for community members. For miners, we performed three sets of analyses.

**Figure 2.**
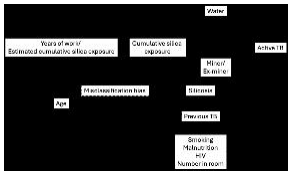
Directed acyclic diagram of the risk of microbiological TB In the first, main analyses, the primary exposure was the number of years of work and secondary exposure was cumulative silica exposure. For the second analyses, the exposure remained the same but mediation via silicosis was performed. For the third analysis, described below, the primary exposure was water. Number in room is the number of other persons that the individual sleeps in the same room with. The dotted lines represent sensitivity analysis (removal of previous TB diagnosis from the model) in the mediation analysis.

First, we estimated the total effect of silica exposure on the risk of microbiological TB using logistic regression, without adjusting for silicosis. The primary exposure was categorised years of work; we then repeated the analysis using cumulative silica exposure (estimated previously [22]) modelled as a restricted cubic spline. We adjusted only for key confounders: age (categorised), self-reported previous TB, number of people sleeping in the same room (categorised), smoking (current, ex- or never), malnutrition (reported meals per day) and HIV (self-report and/or test result). Sex was not included as all miners and ex-miners were male. Sparse data precluded testing for an HIV–silicosis interaction. A sensitivity analysis was restricted to participants without radiological silicosis.

Second, we performed a causal mediation analysis [12] to estimate the proportion of the excess absolute risk of microbiological TB in each years-of-work category (vs 0–4 years) mediated by silicosis (ILO ≥1/0). In a sensitivity analysis, we removed adjustment for previous TB, assuming that previous TB was caused by silica exposure, directly or via silicosis, to provide an upper limit for the mediating effect of silicosis.

Third, we tested the effect of reported water suppression. Because the causal structure differed (Figure 2) and silicosis could confound the relationship between years of work and TB, both silica exposure and silicosis were included. We tested for an interaction between water suppression and silicosis using ANOVA.

To address selection bias we used a quasi-binomial logistic model to accommodate non-integer inverse probability weights. It was not possible to weight the mediation analysis. Missing data were handled using multiple imputation [22] except for 32 miners without a CXR who were excluded from silicosis analyses.

## Ethics

Favourable opinions were received from TIDI (KNCHREC/00075/2023), the Tanzanian National Institute for Medical Research (NIMR/HQ/R.8a/Vol.IX/4424) and the Imperial College Research Ethics Committee (22IC7870).

## Results

### Participant characteristics

Of 1341 participants enrolled in the study, the majority 1121 (84%) were current miners with a further 93 (7%) ex-miners and 127 (9%) community members (Figure 3). Participant demographics by group are presented in a separate publication [22]. Sputum results were unavailable for 186/1121 (17%) miners, 21/93 (23%) ex-miners and 45/127 (35%) community members. In total, 66/1341 (4.9%) participants were diagnosed with active TB; microbiological prevalence was 59/1341 (4.4%); HIV prevalence was 52/1341 (3.9%) in all participants.

**Figure 3.**
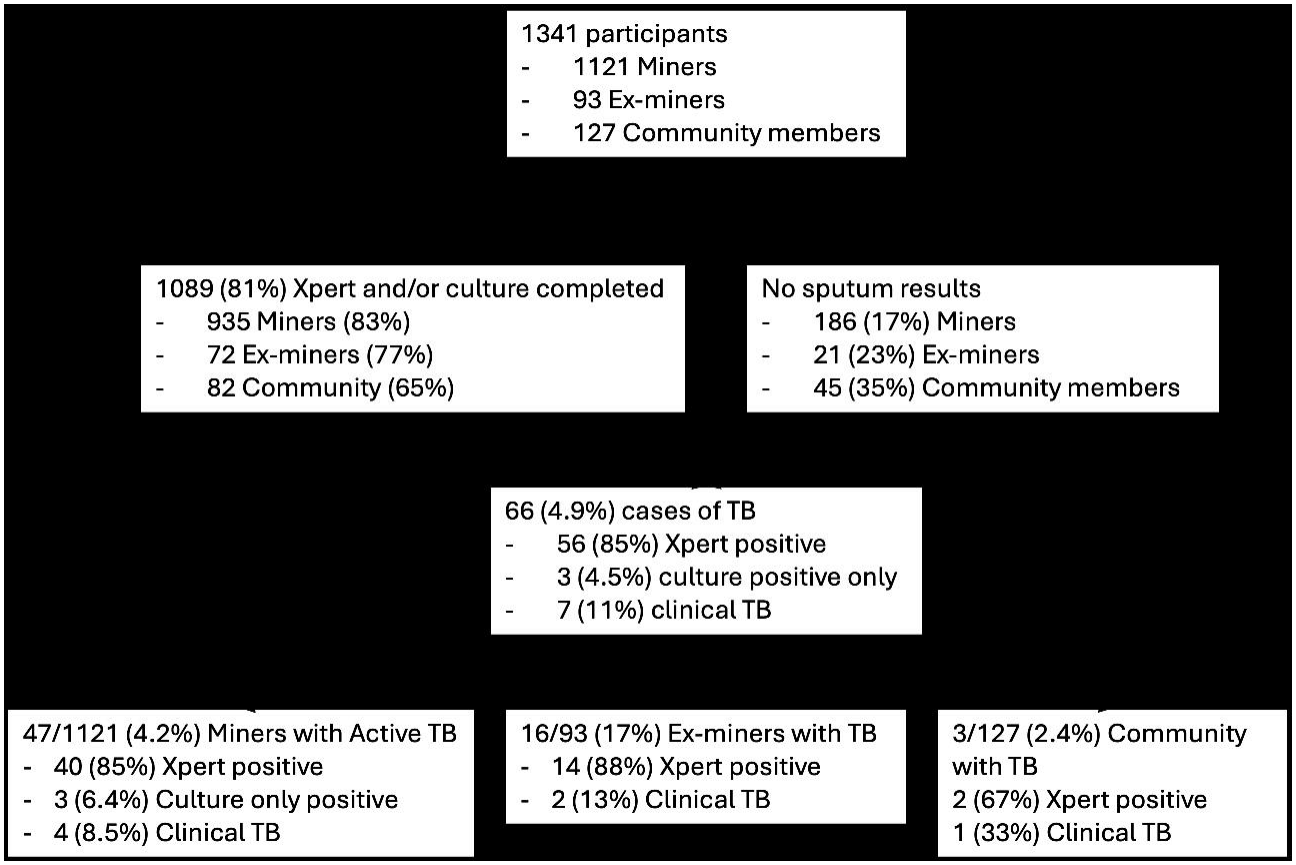
Flow chart of participants with result for active TB

Compared to those without TB, miners and ex-miners with TB were older, had worked longer and more often had silicosis, previous TB and HIV (Table 1). Being a never smoker was more frequent among miners and ex-miners who did not have TB (54%) compared to those who had clinical (33%) or microbiological TB (39%). Dust zone, mine size and reported water suppression were evenly distributed across groups. The clinical characteristics of the three community members with current TB are shown in Supplement 1.

**Table 1.**
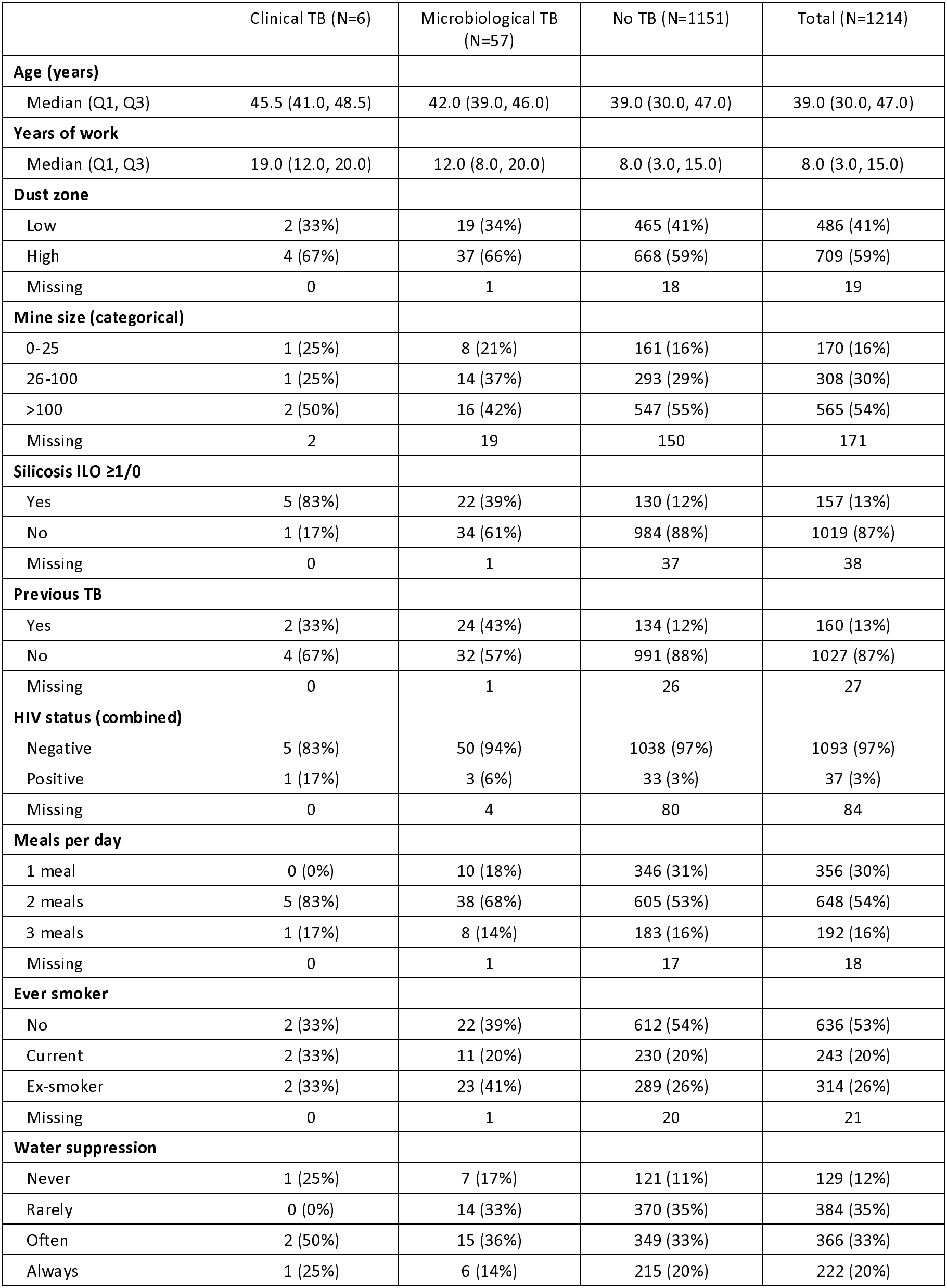
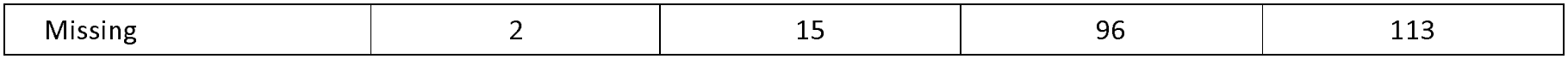
Demographics of miners and ex-miners according to TB status. Dust zone includes those who ever worked as drillers or blasters; low included all other jobs.

|  | Clinical TB (N=6) | Microbiological TB (N=57) | No TB (N=1151) | Total (N=1214) |
|---|---|---|---|---|
| **Age (years)** |  |  |  |  |
| Median (Q1, Q3) | 45.5 (41.0, 48.5) | 42.0 (39.0, 46.0) | 39.0 (30.0, 47.0) | 39.0 (30.0, 47.0) |
| **Years of work** |  |  |  |  |
| Median (Q1, Q3) | 19.0 (12.0, 20.0) | 12.0 (8.0, 20.0) | 8.0 (3.0, 15.0) | 8.0 (3.0, 15.0) |
| **Dust zone** |  |  |  |  |
| Low | 2 (33%) | 19 (34%) | 465 (41%) | 486 (41%) |
| High | 4 (67%) | 37 (66%) | 668 (59%) | 709 (59%) |
| Missing | 0 | 1 | 18 | 19 |
| **Mine size (categorical)** |  |  |  |  |
| 0-25 | 1 (25%) | 8 (21%) | 161 (16%) | 170 (16%) |
| 26-100 | 1 (25%) | 14 (37%) | 293 (29%) | 308 (30%) |
| >100 | 2 (50%) | 16 (42%) | 547 (55%) | 565 (54%) |
| Missing | 2 | 19 | 150 | 171 |
| **Silicosis ILO ≥1/0** |  |  |  |  |
| Yes | 5 (83%) | 22 (39%) | 130 (12%) | 157 (13%) |
| No | 1 (17%) | 34 (61%) | 984 (88%) | 1019 (87%) |
| Missing | 0 | 1 | 37 | 38 |
| **Previous TB** |  |  |  |  |
| Yes | 2 (33%) | 24 (43%) | 134 (12%) | 160 (13%) |
| No | 4 (67%) | 32 (57%) | 991 (88%) | 1027 (87%) |
| Missing | 0 | 1 | 26 | 27 |
| **HIV status (combined)** |  |  |  |  |
| Negative | 5 (83%) | 50 (94%) | 1038 (97%) | 1093 (97%) |
| Positive | 1 (17%) | 3 (6%) | 33 (3%) | 37 (3%) |
| Missing | 0 | 4 | 80 | 84 |
| **Meals per day** |  |  |  |  |
| 1 meal | 0 (0%) | 10 (18%) | 346 (31%) | 356 (30%) |
| 2 meals | 5 (83%) | 38 (68%) | 605 (53%) | 648 (54%) |
| 3 meals | 1 (17%) | 8 (14%) | 183 (16%) | 192 (16%) |
| Missing | 0 | 1 | 17 | 18 |
| **Ever smoker** |  |  |  |  |
| No | 2 (33%) | 22 (39%) | 612 (54%) | 636 (53%) |
| Current | 2 (33%) | 11 (20%) | 230 (20%) | 243 (20%) |
| Ex-smoker | 2 (33%) | 23 (41%) | 289 (26%) | 314 (26%) |
| Missing | 0 | 1 | 20 | 21 |
| **Water suppression** |  |  |  |  |
| Never | 1 (25%) | 7 (17%) | 121 (11%) | 129 (12%) |
| Rarely | 0 (0%) | 14 (33%) | 370 (35%) | 384 (35%) |
| Often | 2 (50%) | 15 (36%) | 349 (33%) | 366 (33%) |
| Always | 1 (25%) | 6 (14%) | 215 (20%) | 222 (20%) |
| Missing | 2 | 15 | 96 | 113 |

### Risk factors for TB transmission

Most miners slept at their mine (788/1112, 71%) while 107/1109 (10%) shared a room with 10 or more others. TB did not appear more frequent among those sharing a room or recalling a TB contact (Supplement 2). Of miners not sleeping at home, 370/1001 (37%) had returned home, mostly to surrounding regions, in the past week. Of those living in the community, 88/319 (28%) shared a room with a child.

### Tuberculosis prevalence

Among miners, the unweighted prevalence of microbiological TB was 3.8% (43/1121, 95% CI 2.7%, 5.0%) (Table 2). The weighted prevalence was slightly higher at 4.5% (95% CI 3.1%, 6.0%). Among ex-miners, the unweighted microbiological TB prevalence was 15.1% (14/93, 95% CI 7.8%, 22.3%). Microbiological prevalence was lowest among community members (2/127, 1.6%; 95% CI 0.0%, 3.7%).

**Table 2.** Weighted and unweighted microbiological and active TB prevalence among miners, ex-miners and community members with readable CXRs.

| Study group | Prevalence | Total sample (n) | Microbiological TB cases (n) | Microbiological TB prevalence (95% CI) | Active TB cases | Active TB prevalence (95% CI) |
|---|---|---|---|---|---|---|
| Miners | Unweighted | 1121 | 43 | 3.8<br>(2.7, 5.0) | 47 | 4.2<br>(3.0, 5.4) |
| Miners | Weighted | 1121 | - | 4.5<br>(3.1, 6.0) | - | 4.7<br>(3.3, 6.3) |
| Ex-miners | Unweighted | 93 | 14 | 15.1<br>(7.8, 22.3) | 16 | 17.2<br>(9.5, 24.9) |
| Community | Unweighted | 127 | 2 | 1.6<br>(0.0, 3.7) | 3 | 2.4<br>(0.0, 5.0) |

Confidence intervals for weighted and non-weighted miner calculated with bootstrapping, and for ex-miners and community through the Wald normal approximation.

### Microbiological TB results

Among participants with TB who had semi-quantitative Xpert results (50/56, 89%), the most frequent grades were “Low” (20/50, 40%) and “Trace” (11/50, 22%). Of all 59 microbiologically positive participants, 34 (58%) were culture positive. A detailed description of microbiological outcomes is in Supplement 3.

### Description of TB risk according to years of work

Among current miners, microbiological TB prevalence rose stepwise from 1.1% (4/374) at 0–4 years of work to 7.0% (15/215) at 20 or more years (Figure 4). Among ex-miners prevalence peaked at 5–9 years of previous mining work (6/21, 29%), although subgroup numbers were few.

**Figure 4.**
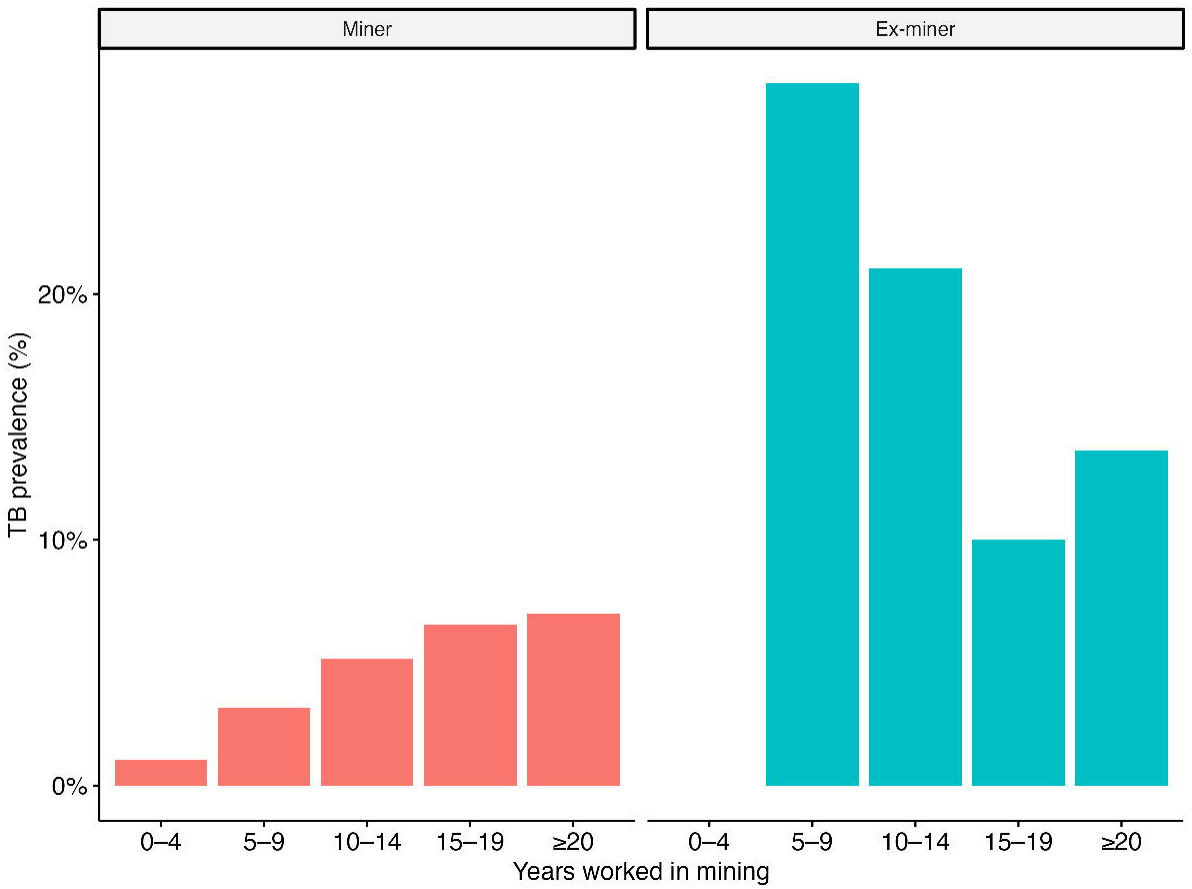
Bar chart of the prevalence of microbiological TB among miners and ex-miners (n=1214) according to measures of silica exposure A. Years worked in mining B. Estimated cumulative respirable crystalline silica (RCS) exposure

### Modelling silica exposure and TB risk

Among current miners, all categories above 0–4 years of work had two- to three-fold higher odds of microbiological TB, although confidence intervals included 1 (Table 3). Among other model variables, associations were observed with previous TB (aOR 3.2, 95% CI 1.7, 6.0), two meals compared to one meal per day (aOR 2.3, 95% CI 1.1, 4.5) and increasing numbers sharing a room (aOR 1.8, 95% CI 0.7, 4.5); HIV and smoking were not associated with TB (Supplement 4). In the sensitivity analyses, restriction to participants without radiographic silicosis produced similar effect sizes for years of work (Supplement 5). With cumulative silica exposure, adjusted TB risk rose rapidly, then plateaued (Supplement 6), remaining above baseline. Risk was higher with previous TB, peaking above 15% at 25–50 mg/m^3^-years, with wide, overlapping confidence intervals.

**Table 3.** Total effect of number of years of work on the risk of microbiological TB among miners. Odds ratios are adjusted for age (categorised), self-reported previous TB, number of people sleeping in the same room (categorised), smoking (current, ex- or never), malnutrition (reported meals per day) and HIV (self-report and/or test result).

| Years of work | Total | No TB | Microbiological TB | Adjusted odds ratio of microbiological TB (95% CI) |
|---|---|---|---|---|
| **Miners** |  |  |  |  |
| 0-4 years | 374 | 370 (99%) | 4 (1%) | 1 (reference) |
| 5-9 years | 251 | 243 (97%) | 8 (3%) | 2.1 (0.7, 5.8) |
| 10-14 years | 174 | 165 (95%) | 9 (5%) | 2.7 (0.9, 8.1) |
| 15-19 years | 107 | 100 (93%) | 7 (7%) | 2.4 (0.7, 7.9) |
| ≥20 years | 215 | 200 (93%) | 15 (7%) | 2.8 (0.9, 8.4) |

Among ex-miners, univariable odds ratios demonstrated no clear association between microbiological TB an the number of years of work (Supplement 7); there was increased odds of among those with silicosis (OR 3.5, 95% CI 1.0, 12.0) and previous TB (OR 7.9, 95% CI 2.0, 30.9).

The proportion of TB risk mediated by silicosis appeared to rise stepwise with years of work, although confidence intervals were very wide (Table 4). At 5–9 years, the absolute excess risk over 0–4 years was 2.1% (95% CI -0.8%, 5.1%), of which 0.1% (95% CI -0.2%, 0.4%) was mediated by silicosis (proportion mediated 4.0%). At 20 or more years, excess risk was 3.4% (95% CI -0.1%, 7.2%), of which 0.5% (95% CI - 0.1%, 1.3%) was mediated by silicosis (proportion mediated 13.6%). When previous TB was removed from the analysis, the total effect at 20 or more years rose to 4.0% (95% CI 0.8%, 7.7%) and the proportion mediated to 18.9% (Supplement 8).

**Table 4.**
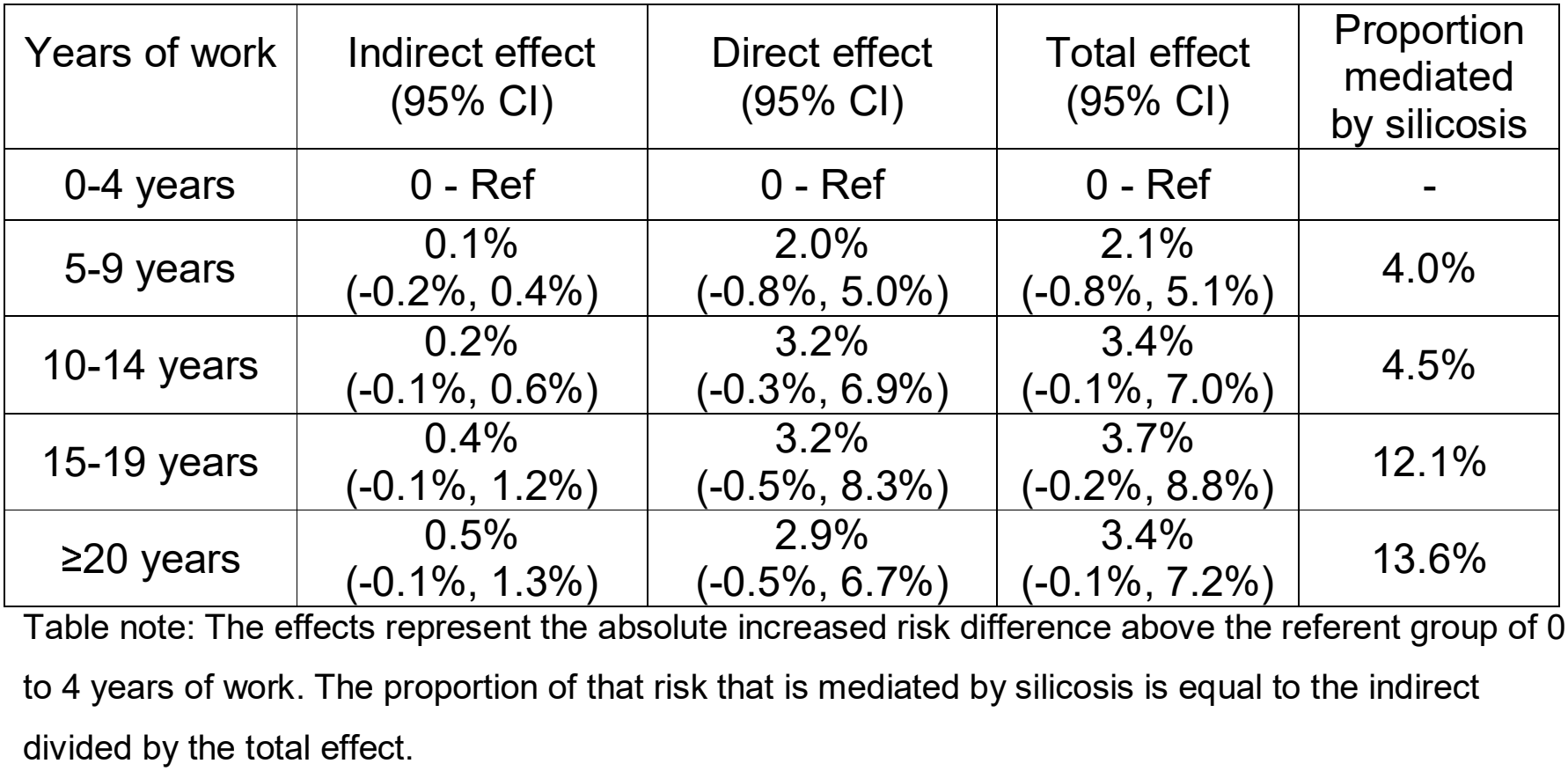
The indirect (mediated by silicosis), direct and total effect of the number of years of work on the risk of microbiological TB, among miners.

Reported water suppression was not associated with a consistent decrease in the risk of microbiological TB (Supplement 9). However, there was weak evidence of interaction with silicosis (ANOVA, p=0.07). Among miners without silicosis, more frequent water suppression was associated with lower TB risk, but not among those with silicosis (Figure 5). In the former group, always, versus never, using water was associated with lower odds of microbiological TB (aOR 0.16, 95% CI 0.03, 0.90).

**Figure 5.**
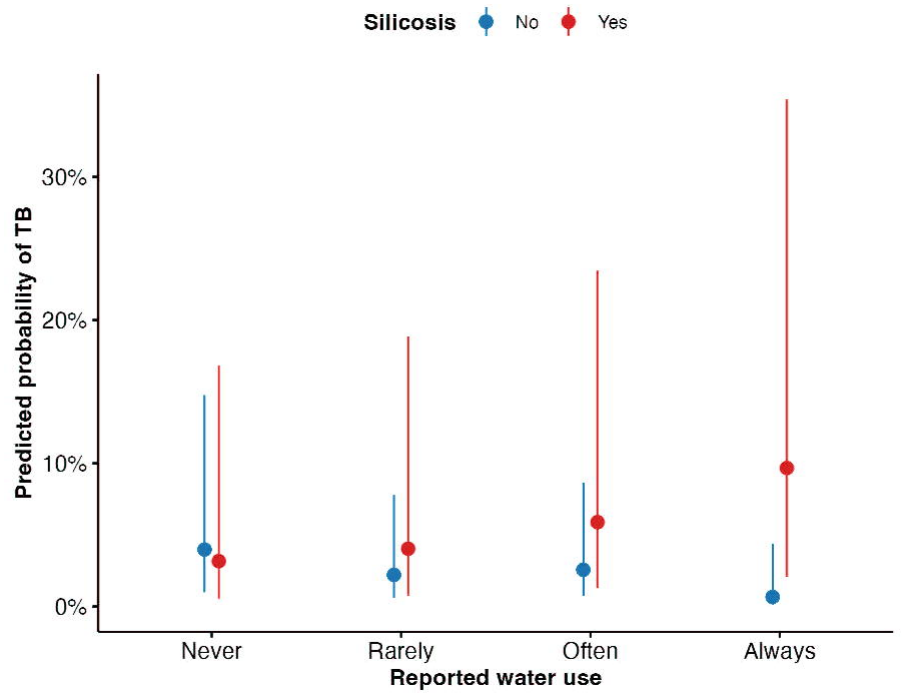
The predicted probability of microbiological TB among miners allowing interaction with silicosis according to reported water use. Figure note: Adjusted variables of age, previous TB, HIV status, meals per day, smoking and persons sleeping in the same room, held in their mean/mode groups.

### TB outcomes

Among 66 participants identified to have active TB, 54 participants successfully completed treatment, two were lost to follow up (both later restarted and completed treatment) and 10 (15%) had died after one year of follow up. Compared with 2024 WHO data [25], treatment success was lower (82% vs 91% in the African region and 90% globally) and mortality higher (15% vs 3.2% and 3.4%, respectively) (Supplement 10). Loss to follow up was 3% for the study cohort compared with 4.6% for the African region and 4.1% globally.

Of the 10 deaths, five occurred on treatment, two after treatment completion, two before treatment (due to patients wishing not to start treatment, despite multiple counselling attempts) and one before notification (clinical TB based on symptoms and imaging on follow up) (Figure 6 and Supplement 11).

**Figure 6.**
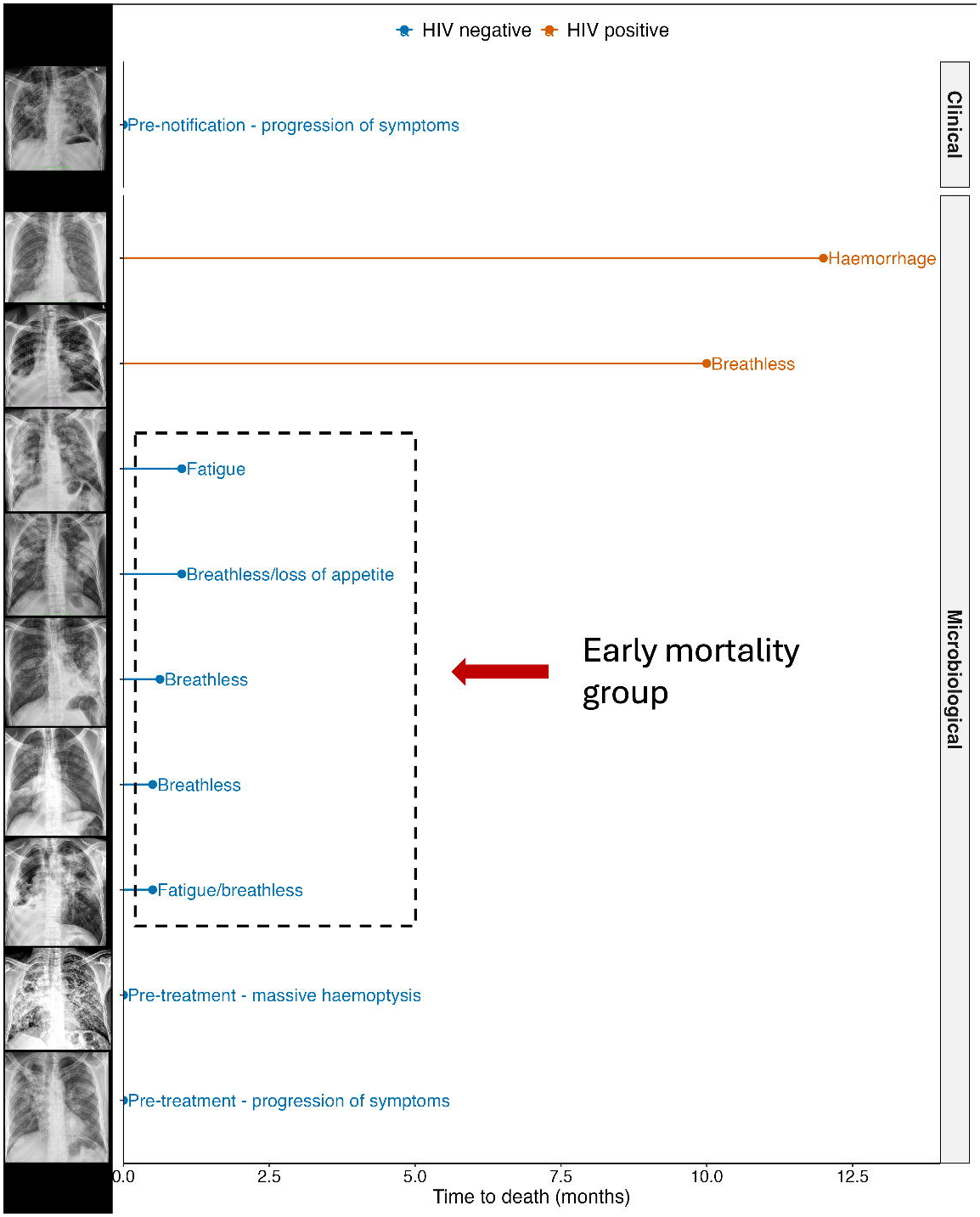
Lollipop graph of participant diagnosed with TB who died according to timing of death Figure note: Facets are separated by those who had clinical or microbiological TB, and colours represent HIV positive (orange) and negative (blue) individuals. The group highlighted in the dashed box represents a group who died in the first month of treatment. Participant who died prior to notification was considered, on review of imaging and initial reported symptoms, to have changes consistent with clinical TB. However, on follow up, was found to have already died. It was considered that – more likely than not – he had died of TB.

All who died were male current (8/10) or ex-miners (2/10). Compared with survivors, those who died on treatment were of similar age, with lower cumulative silica exposure and no excess of silicosis or higher Xpert grades (Supplement 11). Weight loss was more common among those who died than among survivors or those without TB (Supplement 12). Both HIV-positive participants who died did so after treatment completion.

## Discussion

Our cross-sectional study found a high unweighted microbiological TB prevalence of 3.8% among current miners, rising to 4.5% after weighting to adjust for selection bias. This finding supports concerns that TB prevalences in small-scale mining populations are high and that results of screening studies are broadly representative [2]. Among ex-miners, microbiological TB prevalence was very high (15.1%), in keeping with their high silicosis prevalence and other published estimates e.g. former gold miners in Lesotho [26,27]. Although cases were few, unlike current miners, prevalence appeared to peak at 5–9 years suggesting a healthy worker effect. Among community members, TB prevalence (1.6%) was higher than the Tanzanian national prevalence (0.30%) [28]. It was lower than in a previous study in Mererani (7.0%) [9], although that community sample included only men and did not exclude ex-miners. Compared with 0–4 years of work, all higher years of work categories had two- to three-fold higher odds of TB, suggesting a relatively early rise in risk after starting work. In keeping with a previous analysis, restriction to participants without radiographic silicosis did not suggest differential bias due to subradiographic silicosis [5].

Unlike previous analyses [5–7], we treated silicosis as a mediator rather than a confounder. We found that the early increase in risk was predominantly a direct effect of silica exposure. The proportion mediated by silicosis rose with years of work, from 4.0% at 5–9 years to 13.6% at 20 or more years (Table 4). This is in keeping with higher silicosis prevalences at longer exposures, less of which is subradiographic [5,29,30]. Our analysis assumed that silicosis depends only on silica exposure and that there is no unmeasured silicosis–TB confounding [12]. In the latter case this remains possible although major confounders (e.g. age, HIV and nutritional intake) were included. Assuming all previous TB resulted from silica exposure produced a larger, more stepwise effect of years of work and a higher proportion mediated by silicosis. Although this assumption is imperfect, as some TB may predate mining or reflect other risk factors, it provides a pragmatic upper limit for mediation by silicosis. Historically, silicosis has received the greatest focus as a risk factor for TB among miners [4]. Our results suggest that, at a 12% silicosis prevalence, cumulative silica exposure is probably a more important determinant of TB prevalence than silicosis, particularly among those with shorter work durations. This is biologically plausible, as silica impairs macrophage function independently of silicotic nodules [31], although nodules may further facilitate TB replication [13,21].

Among small-scale miners, little is known about living conditions and social networks. In our study, most small-scale miners reportedly slept at the mine (71%). Though few (10%) shared a room with 10 or more people, doing so may have conferred some increased risk of TB. The effect of crowded dormitories on TB risk in South African gold mines remains unclear [32,33]. Most miners (62%) returned home at least monthly while over a quarter of the 319 miners living permanently in the community shared a room with a child. In a separate study, whole genome sequencing of isolates from this study demonstrated transmission was common and occurred between miners, ex-miners and community members (*unpublished – manuscript in preparation*). A separate contact tracing exercise of index cases from this study found 6.6% of adult home contacts had microbiological TB (*unpublished – manuscript submitted*). Together these data suggest that greater integration than in historical large-scale mining cohorts may mean TB transmission between miners and community contacts is more frequent and concurrent.

HIV was not associated with TB, unlike in earlier South African mining studies [7,34] and a more recent Zimbabwean study [8]. This may be because miner HIV prevalence was relatively low (3.4%) and HIV positive participants were often established on antiretroviral therapy (67%). However, residual confounding from missing HIV diagnoses (present in 6.9% of miners/ex-miners) may have occurred.

In our study, only 58% of participants with Xpert positive results had culture confirmed disease, in part reflecting challenging sample logistics in this setting. Xpert positivity without culture growth may reflect non-viable bacilli after previous TB [35]. However, all culture-negative or culture-contaminated participants who had previous TB had suspected clinical TB and symptomatically improved with treatment. Trace results were reported in 22% of participants, all of whom met our criteria for treatment. Support for a high index of suspicion in this group comes from a recent cohort study, which found that a third of patients with a “Trace” Ultra result and no clinical TB, based on presentation and CXR or CT scan at baseline, proceeded to have culture confirmed TB within 2 years of follow up; risk was highest with abnormal baseline imaging [36].

Among those without silicosis, increasing levels of reported water suppression appeared to be associated with a reduced risk of TB, although confidence intervals overlapped. One possible explanation for this is that, among those without silicosis, TB is more dependent on ongoing silica exposure than if silicosis is present. This may explain the continued risk of TB noted in ex-miners [26,27]. Historical data support the effectiveness of dust reduction. Among US granite workers, approximately 10-fold reductions in silica exposures between 1920 and 1940 led to 5.1 times reductions in deaths from TB [37]. In the 1960s, TB deaths were 5.5 times higher in a Sicilian mine with 10-fold higher silica exposure than an otherwise similar mine [38]. Reduced silica dust has other benefits such as less silicosis and lung cancer [39]. In a linked analysis of this study data, reported water suppression was also associated with a reduced risk of silicosis [22]. Water suppression has been demonstrated to be effective (90-99% silica reduction) and feasible in small-scale mining settings [40]. Together, water suppression is a strong trial candidate to reduce TB and silicosis in small-scale mining settings.

Our one-year mortality (15%) was much higher than WHO programmatic figures and than most research cohorts, in which mortality during treatment was often below 10% [41]. It remained higher (12%) even when when limiting to only deaths during treatment (the WHO definition [24]). Our high mortality occurred despite factors generally associated with lower than expected mortality such as healthy working-age men; universal testing that identifies low-symptom, less-severe disease [41]; and a low prevalence of untreated HIV [41]. Anecdotally, deaths were often unknown to treatment centres, suggesting that studies and programme data with incomplete follow-up underestimate unfavourable outcomes among miners [19,42,43]. Despite multiple and concerted efforts, two patients chose not to start treatment and subsequently died. This illustrates the impact that psychosocial aspects of TB diagnosis have on patients and their families.

In our small cohort, mortality did not appear to be associated with silicosis, higher silica exposure or bacillary load. However, unfavourable outcomes, including greater than expected lung function loss, appear more common in silica-exposed individuals and those with silicosis [18,44–46]. Historical and laboratory evidence suggests the interaction of silica and TB exposure may cause an exaggerated immune response; up-to-date studies are needed [47–50].

This study has important limitations. Reasons for TB underdiagnosis include single time-point and pooled sputum [51]. In our cohort group, two of nine microbiological cases were detected only on culture, consistent with Xpert Ultra’s sensitivity of 88% [35]. Although we identified an additional five microbiological and five clinical individuals with TB with targeted follow up testing, diagnosing microbiologically negative TB, particularly alongside silicosis is difficult [20,52]. One death in a patient subsequently diagnosed with clinical TB during our adapted repeated screening protocol may have been prevented by a more streamlined, comprehensive initial testing strategy [23,53]. Overdiagnosis of TB, related to molecular false positives (discussed above) and clinical diagnoses is also possible. Sampling only 17% of the population risks selection bias, for example through self-presentation of unwell participants. However, inverse probability weighting suggested that, if anything, prevalence was underestimated due to under-representation of smaller mines, which appeared to be associated with greater morbidity. Our DAG may be incomplete; for example, poor ventilation and crowding underground may further confound the association between silica and TB. However, animal models show a dose–response effect of silica [54], and TB rates are high (11–22%) in above-ground silica-exposed industries [55]. Nutrition reduces progression to TB among contacts [56] but is hard to measure; daily meals avoided collider bias related to BMI but may have captured nutritional status poorly. Our model may have been underpowered, although the 10-events-per-variable rule is conservative [57] and our main estimates showed no instability.

In conclusion, TB prevalence among miners and ex-miners in Mererani was high, with risk rising soon after starting work, mainly reflecting a direct effect of silica exposure rather than mediation by silicosis. One-year mortality was high among participants diagnosed with TB; the reasons for this require further study. Water suppression as a method of dust reduction is targetable in a clinical trial.

## Author contributions

PH – Conceptualisation, Data Collection, Analysis, Writing – original draft preparation. BS – Conceptualisation, Data Collection, Writing – editing

EM, ID, AM, DR – Data Collection

PC – Conceptualisation

OMK, JF, SM – Conceptualisation, Supervision, Writing – editing

Financial Disclosure Statement: NA

OMK is supported by the NIHR Biomedical Research Centre: Imperial

PH is supported by an MRC Clinical Research Training Fellowship (MR/W024861/1)

## Data availability statement

Data cannot be shared publicly because Tanzanian ethical approvals (TIDI and the National Institute for Medical Research) do not permit unrestricted sharing of individual participant data, in order to protect participant confidentiality. Deidentified individual participant data, with an associated data dictionary defining each field, are available for further work from the Imperial College London Data Protection Office for researchers who meet the criteria for access to confidential data. Data sharing will require a data sharing agreement and notification of the relevant Tanzanian ethics committees.

## Data Availability

https://github.com/pjhowlett/phd

