## Supplement 1 for "The prevalence of tuberculosis among small-scale miners in Tanzania and its association with silica exposure: a cross-sectional study"

### Supplement 1: Clinical characteristics of community participants, according to active TB status

|  | No TB (N=124) | TB (N=3) | Total (N=127) |
| --- | --- | --- | --- |
| **Age (years)** |  |  |  |
| Median (Q1, Q3) | 50.0 (43.0, 62.0) | 40.0 (34.0, 43.0) | 50.0 (43.0, 62.0) |
| **Sex** |  |  |  |
| Male | 54 (44%) | 2 (67%) | 56 (44%) |
| Female | 70 (56%) | 1 (33%) | 71 (56%) |
| Missing | 0 | 0 | 0 |
| **Job category** |  |  |  |
| Panning mine tailings | 79 (65%) | 0 (0%) | 79 (63%) |
| Selling food/drink | 6 (5%) | 1 (33%) | 7 (6%) |
| Other | 37 (30%) | 2 (67%) | 39 (31%) |
| Missing | 2 | 0 | 2 |
| **Silicosis ILO >=1/0** |  |  |  |
| Yes | 8 (7%) | 2 (67%) | 10 (9%) |
| No | 106 (93%) | 1 (33%) | 107 (91%) |
| Missing | 10 | 0 | 10 |
| **Previous TB** |  |  |  |
| Yes | 7 (6%) | 1 (33%) | 8 (6%) |
| No | 114 (94%) | 2 (67%) | 116 (94%) |
| Missing | 3 | 0 | 3 |
| **HIV status (combined)** |  |  |  |
| Negative | 93 (88%) | 1 (33%) | 94 (86%) |
| Positive | 13 (12%) | 2 (67%) | 15 (14%) |
| Missing | 18 | 0 | 18 |
| **Meals per day** |  |  |  |
| 1 meal | 28 (23%) | 1 (33%) | 29 (23%) |
| 2 meals | 69 (56%) | 2 (67%) | 71 (56%) |
| 3 meals | 27 (22%) | 0 (0%) | 27 (21%) |
| Missing | 0 | 0 | 0 |
| **Ever smoker** |  |  |  |
| Yes | 25 (20%) | 0 (0%) | 25 (20%) |
| No | 99 (80%) | 3 (100%) | 102 (80%) |
| Missing | 0 | 0 | 0 |
