## Supplement 2 for "The prevalence of tuberculosis among small-scale miners in Tanzania and its association with silica exposure: a cross-sectional study"

### Supplement 2: Social contacts and transmission risk factors for tuberculosis among miners

|  | No TB (N=1074) | TB (N=47) | Total (N=1121) |
| --- | --- | --- | --- |
| **Sleep location** |  |  |  |
| Mine | 756 (71%) | 32 (68%) | 788 (71%) |
| Mererani | 179 (17%) | 11 (23%) | 190 (17%) |
| Arusha | 59 (6%) | 3 (6%) | 62 (6%) |
| Other | 71 (7%) | 1 (2%) | 72 (6%) |
| Missing | 9 | 0 | 9 |
| **Number in room** |  |  |  |
| None | 327 (31%) | 14 (30%) | 341 (31%) |
| 1 to 4 | 513 (48%) | 23 (49%) | 536 (48%) |
| 5 to 9 | 120 (11%) | 5 (11%) | 125 (11%) |
| 10 or more | 102 (10%) | 5 (11%) | 107 (10%) |
| Missing | 12 | 0 | 12 |
| **Home TB contact** |  |  |  |
| Yes | 135 (13%) | 6 (13%) | 141 (13%) |
| No | 592 (55%) | 29 (62%) | 621 (56%) |
| Don’t know | 340 (32%) | 12 (26%) | 352 (32%) |
| Missing | 7 | 0 | 7 |
| **Work TB contact** |  |  |  |
| Yes | 290 (27%) | 15 (32%) | 305 (27%) |
| No | 271 (25%) | 15 (32%) | 286 (26%) |
| Don’t know | 510 (48%) | 17 (36%) | 527 (47%) |
| Missing | 3 | 0 | 3 |
| **Last visit home** |  |  |  |
| Less than week | 357 (37%) | 13 (30%) | 370 (37%) |
| Week to a month | 243 (25%) | 11 (26%) | 254 (25%) |
| Month to a year | 204 (21%) | 12 (28%) | 216 (22%) |
| Over a year | 154 (16%) | 7 (16%) | 161 (16%) |
| Living at home | 117 | 4 | 111 |
| Missing | 9 | 0 | 9 |
| **Hometown** |  |  |  |
| Manyara | 236 (22%) | 5 (11%) | 241 (22%) |
| Arusha | 383 (36%) | 19 (40%) | 402 (36%) |
| Kilimanjaro | 243 (23%) | 8 (17%) | 251 (23%) |
| Other | 200 (19%) | 15 (32%) | 215 (19%) |
| Missing | 12 | 0 | 12 |
| **Shared room with child** |  |  |  |
| Yes | 83 (27%) | 5 (33%) | 88 (28%) |
| No | 221 (73%) | 10 (67%) | 231 (72%) |
| Missing | 756 (71%) | 32 (68%) | 788 (71%) |
