## Supplement 3 for "The prevalence of tuberculosis among small-scale miners in Tanzania and its association with silica exposure: a cross-sectional study"

### Supplement 3. Summary of microbiological TB results

Of 1341 participants, 1091 (81%) had an Xpert Ultra result, of whom 56 were positive for Mtb (Supplementary Table 3.1). Semi-quantitative grades were available for 50 (89%): “Low” was most frequent (20/50, 40%), followed by “Trace” (11/50, 22%), “High” (7/50, 14%), and “Medium” and “Very low” (6/50, 12% each). Although numbers were small, higher grades appeared more common among ex-miners and community members than among miners. “High” or “Medium” results made up 8/12 (67%) of graded results among ex-miners and 1/2 among community members, compared with 4/36 (11%) among miners, whereas “Low”, “Very low” or “Trace” results made up 32/36 (89%) among miners and 4/12 (33%) among ex-miners. Of the 11 participants with “Trace” results, 10 (91%) had an abnormal CXR, reported as possible or probable TB in 9 (82%).

MGIT culture results were available for 275 participants: 34 (12%) grew Mtb complex, 211 (77%) were negative, 28 (10%) were contaminated and two samples leaked. Of the 59 microbiologically positive participants, 34 (58%) were culture positive, 14 (24%) culture negative and 5 (8%) contaminated, and 6 (10%) had no culture sent. Most active TB cases (56/66, 85%) were diagnosed at initial screening; the remaining 10 (15%) were diagnosed during follow-up of participants with high-risk imaging. Half of these follow-up cases (5/10) were clinical diagnoses, compared with 2/56 (4%) at initial screening.

Of the 14 Xpert-positive, culture-negative participants, five had “Trace” results and three reported previous TB: a miner with a “Trace” result treated 10 years earlier; a 47-year-old ex-miner with a “Medium” result, treated two years earlier, in whom TB was suspected clinically because of symptoms and multiple cavities with a pleural effusion on CXR, and who died four weeks into treatment; and a 35-year-old ex-miner treated three years earlier, with no semi-quantitative result, who had marked CXR changes and improved on treatment.

Of the five participants with contaminated cultures, four reported previous TB, treated two, three, three and eight years earlier. The two with “Low” results (treated two and three years earlier) improved on treatment. One asymptomatic participant with a “Trace” result, treated three years earlier, was diagnosed on the basis of a large, confluent left upper zone opacity considered more consistent with active TB than post-TB lung disease; he initially declined treatment but later completed it with symptomatic improvement.

Of the six participants with no culture sent, two miners with TB symptoms, CXR changes compatible with active TB and no previous TB had “Trace” and “Low” results, respectively. Two participants treated for TB three years earlier had no semi-quantitative result recorded; both had compatible CXR changes, although one had no baseline TB symptoms. The remaining two, both with “Medium” results, had symptoms and compatible CXR changes. All six improved clinically on treatment.

**Supplementary Table 3.1. GeneXpert Ultra results according to tuberculosis liquid culture results (Mycobacterial Growth Indicator Tube)**

|  | Community (N=127) | Ex-miner (N=93) | Miner (N=1121) | Total (N=1341) |
| --- | --- | --- | --- | --- |
| **Xpert Ultra result (n = 56)** |  |  |  |  |
| High | 1 (0.8%) | 4 (4.3%) | 2 (0.2%) | 7 (0.5%) |
| Medium | 0 (0.0%) | 4 (4.3%) | 2 (0.2%) | 6 (0.4%) |
| Low | 1 (0.8%) | 3 (3.2%) | 16 (1.4%) | 20 (1.5%) |
| Very low | 0 (0.0%) | 0 (0.0%) | 6 (0.5%) | 6 (0.4%) |
| Trace | 0 (0.0%) | 1 (1.1%) | 10 (0.9%) | 11 (0.8%) |
| Negative | 80 (63.0%) | 60 (64.5%) | 895 (79.8%) | 1035 (77.2%) |
| Not recorded | 0 (0.0%) | 2 (2.2%) | 4 (0.4%) | 6 (0.4%) |
| Not performed | 45 (35.4%) | 19 (20.4%) | 186 (16.6%) | 250 (18.6%) |
| **TB culture results (n = 275)** |  |  |  |  |
| *Mtb* complex | 1 (50.0%) | 9 (64.3%) | 24 (9.3%) | 34 (12.4%) |
| Contaminated | 1 (50.0%) | 0 (0.0%) | 27 (10.4%) | 28 (10.2%) |
| Sample leaked | 0 (0.0%) | 0 (0.0%) | 2 (0.8%) | 2 (0.7%) |
| Negative | 0 (0.0%) | 5 (35.7%) | 206 (79.5%) | 211 (76.7%) |
| Missing | 125 | 79 | 862 | 1066 |
| **When diagnosed with TB** |  |  |  |  |
| Screening TB | 3 (100.0%) | 12 (75.0%) | 41 (87.2%) | 56 (84.8%) |
| Follow up TB | 0 (0.0%) | 4 (25.0%) | 6 (12.8%) | 10 (15.2%) |
| Missing | 124 | 77 | 1074 | 1275 |

**Supplementary Table 3.2. GeneXpert Ultra result compared to TB culture results**

|  |  | Culture result | | | | |  |
| --- | --- | --- | --- | --- | --- | --- | --- |
|  |  | Mtb complex (N=34) | Negative (N=211) | Contaminat-ed (N=28) | Sample leaked (N=2) | Not done (N=1066) | Total (N=1341) |
| **Xpert result** | High | 7 (100%) | 0 (0.0%) | 0 (0.0%) | 0 (0.0%) | 0 (0.0%) | 7  (100%) |
|  | Medium | 3 (50.0%) | 1 (16.7%) | 0 (0.0%) | 0 (0.0%) | 2 (33.3%) | 6  (100%) |
|  | Low | 13 (65.0%) | 4 (20.0%) | 2 (10.0%) | 0 (0.0%) | 1 (5.0%) | 20  (100%) |
|  | Very low | 3 (50.0%) | 2 (33.3%) | 1 (16.7%) | 0 (0.0%) | 0 (0.0%) | 6  (100%) |
|  | Trace | 3 (27.3%) | 5 (45.5%) | 2 (18.2%) | 0 (0.0%) | 1 (9.1%) | 11  (100%) |
|  | Negative | 3 (0.3%) | 197 (19.0%) | 23 (2.2%) | 2 (0.2%) | 810 (78.3%) | 1035  (100%) |
|  | Positive – result not recorded | 2 (33.3%) | 2 (33.3%) | 0 (0.0%) | 0 (0.0%) | 2 (33.3%) | 6  (100%) |
|  | Not done | 0 (0.0%) | 0 (0.0%) | 0 (0.0%) | 0 (0.0%) | 250 (100%) | 250  (100%) |
