## Supplement 4 for "The prevalence of tuberculosis among small-scale miners in Tanzania and its association with silica exposure: a cross-sectional study"

### Supplement 4: Full output of logistic regression model of the direct risk of silicosis among current miners (n=1121).

| Variable | Level | aOR (95% CI) |
| --- | --- | --- |
| Years worked | 0 to 4 years | 1 (ref) |
|  | 5 to 9 years | 2.1 (0.7, 5.8) |
|  | 10 to 14 years | 2.7 (0.9, 8.1) |
|  | 15 to 19 years | 2.4 (0.7, 7.9) |
|  | 20 or more years | 2.8 (0.9, 8.4) |
| Age | Less than 30 years | 1 (ref) |
|  | 31 to 40 years | 2 (0.6, 6.2) |
|  | 41 to 60 years | 1.9 (0.6, 6.2) |
|  | More than 60 years | 1.1 (0.1, 8.0) |
| Previous TB | No | 1 (ref) |
|  | Yes | 3.2 (1.7, 6.0) |
| HIV positive | No | 1 (ref) |
|  | Yes | 1.1 (0.3, 3.7) |
| Persons in room | Single occupancy | 1 (ref) |
|  | 1 to 4 persons | 1.2 (0.6, 2.3) |
|  | 5 to 9 persons | 1.4 (0.5, 3.7) |
|  | 10 or more persons | 1.8 (0.7, 4.6) |
| Meals per day | 1 meal | 1 (ref) |
|  | 2 meals | 2.3 (1.1, 4.5) |
|  | 3 meals | 1 (0.3, 3.1) |
| Smoking status | Never smoker | 1 (ref) |
|  | Current smoker | 1.1 (0.5, 2.4) |
|  | Ex-smoker | 1 (0.5, 1.9) |
