## Supplement 5 for "The prevalence of tuberculosis among small-scale miners in Tanzania and its association with silica exposure: a cross-sectional study"

### Supplement 5: Results of the sensitivity analysis of restricting to only participants without radiological silicosis (n=963)

| Variable | Level | aOR (95% CI) |
| --- | --- | --- |
| Years worked | 0 to 4 years | 1 (ref) |
|  | 5 to 9 years | 2.7 (0.7, 10.3) |
|  | 10 to 14 years | 3.3 (0.8, 12.9) |
|  | 15 to 19 years | 3.6 (0.8, 16) |
|  | 20 or more years | 3 (0.7, 12.8) |
| Age | Less than 30 years | 1 (ref) |
|  | 31 to 40 years | 4.6 (0.9, 24.4) |
|  | 41 to 60 years | 3.9 (0.7, 21.7) |
|  | More than 60 years | 3.7 (0.3, 41.8) |
| Previous TB | No | 1 (ref) |
|  | Yes | 2.9 (1.2, 7) |
| HIV positive | No | 1 (ref) |
|  | Yes | 2.4 (0.6, 9.2) |
| Persons in room | Single occupancy | 1 (ref) |
|  | 1 to 4 persons | 2.3 (0.9, 5.8) |
|  | 5 to 9 persons | 2.2 (0.6, 7.6) |
|  | 10 or more persons | 1.8 (0.5, 6.7) |
| Meals per day | 1 meal | 1 (ref) |
|  | 2 meals | 1.7 (0.7, 4.2) |
|  | 3 meals | 1.6 (0.5, 5.4) |
| Smoking status | Never smoker | 1 (ref) |
|  | Current smoker | 1.7 (0.7, 4.1) |
|  | Ex-smoker | 1.2 (0.5, 2.9) |
