## Supplement 6 for "The prevalence of tuberculosis among small-scale miners in Tanzania and its association with silica exposure: a cross-sectional study"

### Supplement 6: Logistic regression model of predicted risk of microbiological TB according to cumulative silica exposure among miners (n=1121)

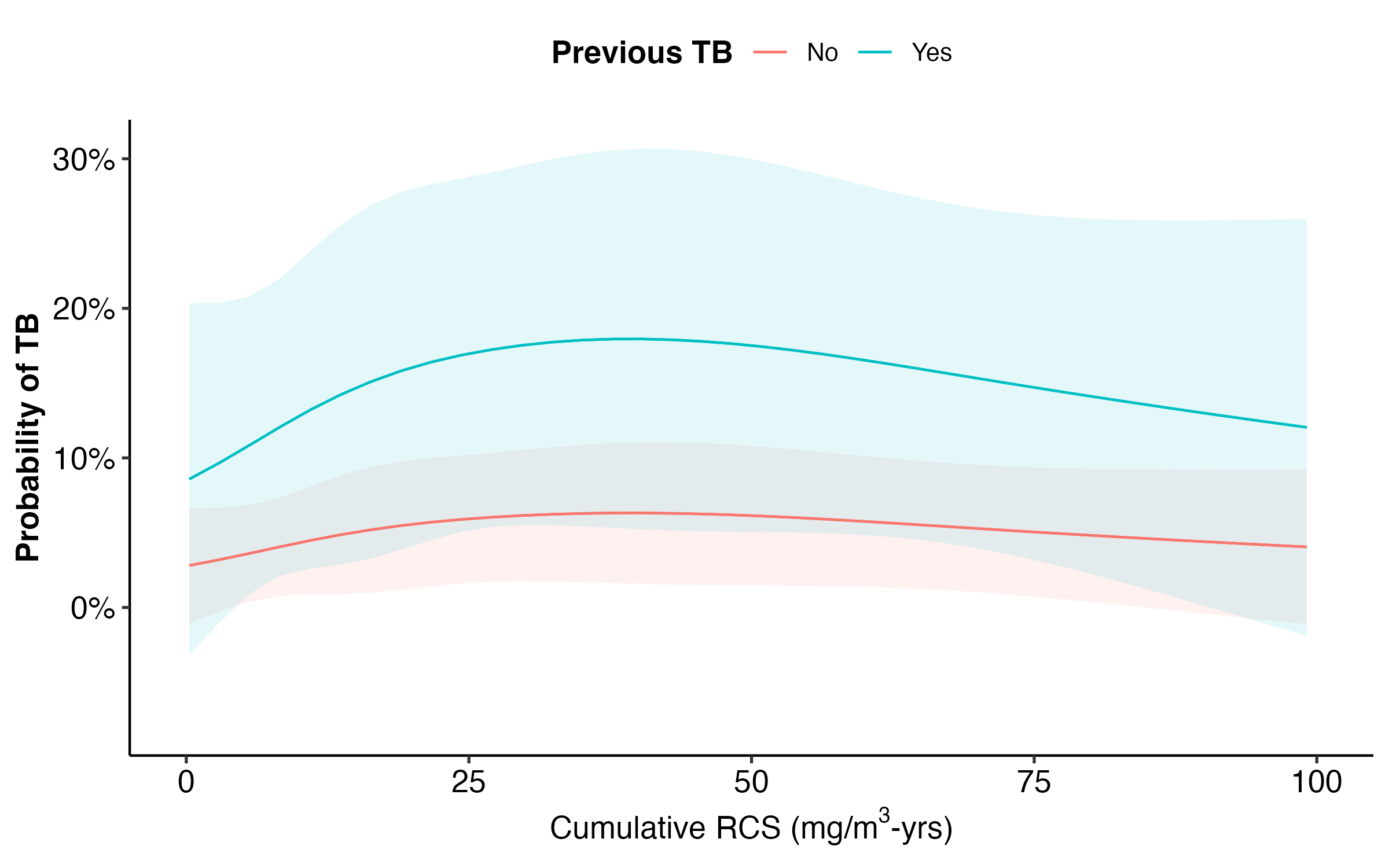

Figure note: Variable held in the mean/mode of age, HIV status, number of meals per day and smoking risk. Coloured lines represent differential risk according to TB status.
