## Supplement 7 for "The prevalence of tuberculosis among small-scale miners in Tanzania and its association with silica exposure: a cross-sectional study"

### Supplement 7: Univariate regression results for ex-miners (n=93) according to risk of microbiological tuberculosis

|  |  | No TB (N=79) | TB (N=14) | OR (95% CI) |
| --- | --- | --- | --- | --- |
| Years worked | 0 to 9 years | 36 (86%) | 6 (14%) | 1 (ref) |
|  | 10 to19 years | 24 (83%) | 5 (17%) | 1.2 (0.3, 4.6) |
|  | 20 or more years | 19 (86%) | 3 (14%) | 0.9 (0.2, 4.2) |
|  | Missing | 0 | 0 | 0 |
| Age | 0 to 30 years | 5 (83%) | 1 (17%) | 1 (ref) |
|  | 31 to 40 years | 13 (76%) | 4 (24%) | 1.5 (0.1, 17.3) |
|  | 41 to 60 years | 46 (84%) | 9 (16%) | 1.0 (0.1, 9.4) |
|  | Over 60 years | 15 (100%) | 0 (0%) | NA |
|  | Missing | 0 | 0 | 0 |
| Silicosis (ILO >= 1/0) | No | 51 (91%) | 5 (9%) | 1 (ref) |
|  | Yes | 23 (74%) | 8 (26%) | 3.5 (1.0, 12.0) |
|  | Missing | 5 | 1 | 6 |
| Previous TB | No | 54 (95%) | 3 (5%) | 1 (ref) |
|  | Yes | 25 (69%) | 11 (31%) | 7.9 (2.0, 30.9) |
|  | Missing | 0 | 0 | 0 |
| Meals per day | 1 meal | 19 (95%) | 1 (5%) | 1 (ref) |
|  | 2 meals | 43 (81%) | 10 (19%) | 4.4 (0.5, 37.0) |
|  | 3 meals | 17 (85%) | 3 (15%) | 3.4 (0.3, 35.4) |
|  | Missing | 0 | 0 | 0 |
| Smoking status | No | 38 (88%) | 5 (12%) | 1 (ref) |
|  | Current | 11 (92%) | 1 (8%) | 0.7 (0.1, 6.6) |
|  | Ex-smoker | 30 (79%) | 8 (21%) | 2.0 (0.6, 6.8) |
|  | Missing | 0 | 0 | 0 |
| Persons in room | Single occupancy | 40 (85%) | 7 (15%) | 1 (ref) |
|  | 1 to 4 persons | 32 (89%) | 4 (11%) | 0.7 (0.2, 2.7) |
|  | 5 to 9 persons | 5 (71%) | 2 (29%) | 2.3 (0.4, 14.2) |
|  | 10 or more persons | 2 (67%) | 1 (33%) | 2.9 (0.2, 35.9) |
|  | Single occupancy | 0 | 0 | 0 |
