## Supplement 8 for "The prevalence of tuberculosis among small-scale miners in Tanzania and its association with silica exposure: a cross-sectional study"

### Supplement 8: Results of the sensitivity analysis of removing previous tuberculosis from the modelling

A. The adjusted odds of years of work, modelled with logistic regression adjusted for: age, HIV status, number of persons sleeping in the same room, number of meals per day and smoking status (n=1121).

| Variable | Level | aOR (95% CI) |
| --- | --- | --- |
| Years worked | 0 to 4 years | 1 (ref) |
|  | 5 to 9 years | 2.1 (0.7, 6.1) |
|  | 10 to 14 years | 2.8 (0.9, 8.3) |
|  | 15 to 19 years | 2.7 (0.8, 9) |
|  | 20 or more years | 3.4 (1.2, 10.2) |

B. The direct and indirect effect, as mediated by silicosis, of the number of years of work on the risk of tuberculosis, following the removal of previous TB from the models. Modelled with logistic regression adjusted for: age, HIV status, number of persons sleeping in the same room, number of meals per day and smoking status (n=1089).

| Years of work  (vs 0-4 years) | Indirect effect (95% CI) | Direct effect  (95% CI) | Total effect  (95% CI) | Proportion mediated by silicosis (95% CI) |
| --- | --- | --- | --- | --- |
| 5-9 years | 0.1%  (-0.1%, 0.4%) | 2.0%  (-0.7%, 5.0%) | 2.1%  (-0.7%, 5.0%) | 4.2% |
| 10-14 years | 0.2%  (-0.1%, 0.6%) | 3.1%  (-0.1%, 6.6%) | 3.3%  (0.1%, 6.8%) | 5.2% |
| 15-19 years | 0.6%  (0.0%, 1.4%) | 3.3%  (-0.5%, 8.4%) | 3.9%  (0.1%, 9.1%) | 15.0% |
| >=20 years | 0.8%  (0.0%, 1.8%) | 3.3%  (-0.1%, 6.9%) | 4.0%  (0.8%, 7.7%) | 18.9% |
