## Supplement 9 for "The prevalence of tuberculosis among small-scale miners in Tanzania and its association with silica exposure: a cross-sectional study"

### Supplement 9: Logistic regression output of risk of microbiological tuberculosis among miners (n=1089) following adjustment for water suppression

| Variable | Level | aOR (95% CI) |
| --- | --- | --- |
| Years worked | 0 to 4 years | 1 (ref) |
|  | 5 to 9 years | 2.1 (0.7, 5.9) |
|  | 10 to 14 years | 2.7 (0.9, 8) |
|  | 15 to 19 years | 2.1 (0.6, 7.1) |
|  | 20 or more years | 2.3 (0.8, 7.1) |
| Age | Less than 30 years | 1 (ref) |
|  | 31 to 40 years | 1.8 (0.6, 5.7) |
|  | 41 to 60 years | 1.7 (0.5, 5.5) |
|  | More than 60 years | 1 (0.1, 8.2) |
| Silicosis (ILO >= 1/0) | No | 1 (ref) |
|  | Yes | 2.4 (1.2, 4.8) |
| Previous TB | No | 1 (ref) |
|  | Yes | 2.4 (1.2, 4.8) |
| HIV positive | No | 1 (ref) |
|  | Yes | 1.4 (0.4, 4.6) |
| Persons in room | Single occupancy | 1 (ref) |
|  | 1 to 4 persons | 1.1 (0.6, 2.2) |
|  | 5 to 9 persons | 1.4 (0.5, 3.8) |
|  | 10 or more persons | 1.7 (0.7, 4.5) |
| Meals per day | 1 meal | 1 (ref) |
|  | 2 meals | 2.4 (1.2, 4.8) |
|  | 3 meals | 1.1 (0.4, 3.4) |
| Smoking status | Never smoker | 1 (ref) |
|  | Current smoker | 1.1 (0.5, 2.4) |
|  | Ex-smoker | 1 (0.5, 1.9) |
| Water | Never | 1 (ref) |
|  | Rarely | 0.7 (0.3, 1.6) |
|  | Often | 0.9 (0.4, 2) |
|  | Always | 0.6 (0.2, 1.6) |
