## Supplement 10 for "The prevalence of tuberculosis among small-scale miners in Tanzania and its association with silica exposure: a cross-sectional study"

### Supplement 10: Treatment outcomes among study participants with active TB compared with WHO regional and global figures from 2024

Figure note: Comparative outcomes as reported in the Global TB Report 2026*.* Bars show the percentage of each cohort achieving treatment success, treatment failure, death during treatment, loss to follow-up, or not evaluated, following the World Health Organization (WHO) outcome classification.

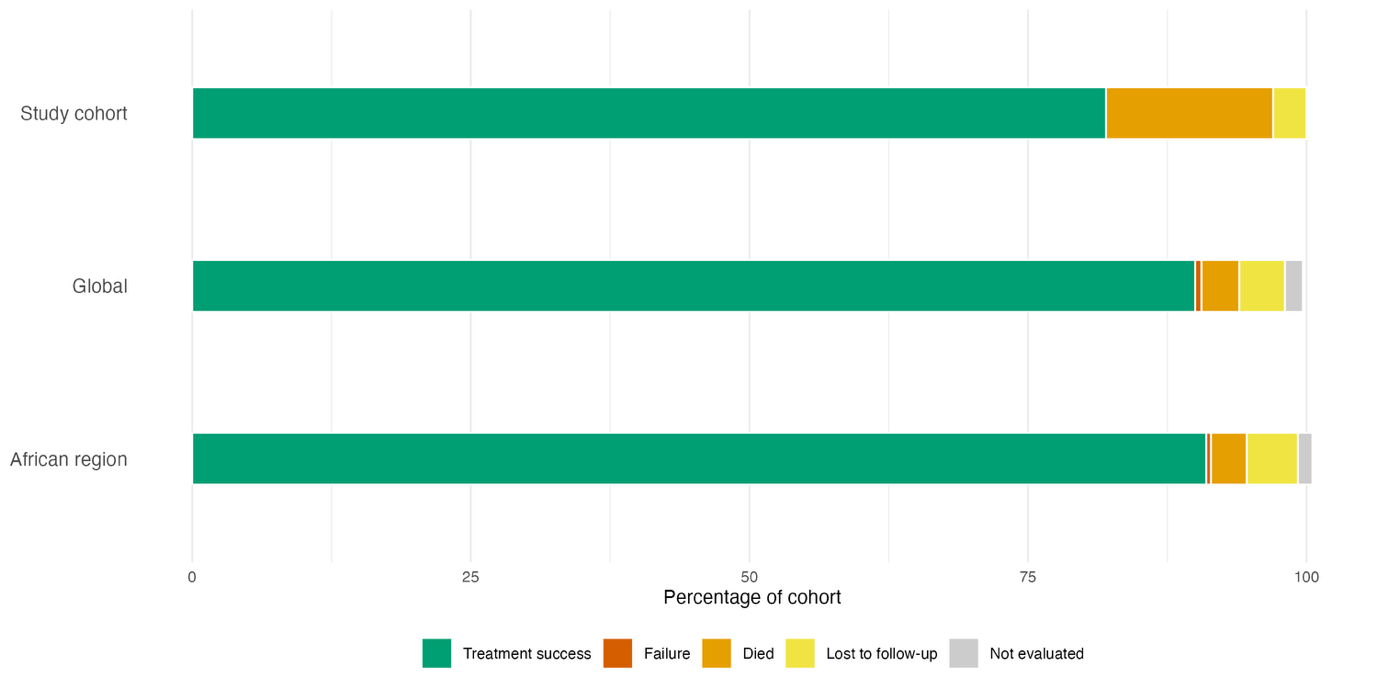
