## Supplement 11 for "The prevalence of tuberculosis among small-scale miners in Tanzania and its association with silica exposure: a cross-sectional study"

### Supplement 11: Descriptive results of participants diagnosed with active tuberculosis (n=66) who had died after 12 months of follow up, separated by death before or during treatment

|  | No (N=56) | Died on treatment (N=7) | Died before treatment (N=3) | Total (N=66) |
| --- | --- | --- | --- | --- |
| **Group** |  |  |  |  |
| Miner | 39 (70%) | 6 (86%) | 2 (67%) | 47 (71%) |
| Ex-miner | 14 (25%) | 1 (14%) | 1 (33%) | 16 (24%) |
| Community | 3 (5%) | 0 (0%) | 0 (0%) | 3 (5%) |
| **Age (years)** |  |  |  |  |
| Median (Q1, Q3) | 42.5 (37.0, 47.0) | 42.0 (40.5, 45.0) | 40.0 (40.0, 41.5) | 42.0 (39.0, 46.8) |
| **Years of work** |  |  |  |  |
| Median (Q1, Q3) | 15.0 (8.0, 20.0) | 13.0 (11.0, 17.5) | 10.0 (9.0, 15.0) | 13.0 (8.5, 20.0) |
| Missing | 3 | 0 | 0 | 3 |
| **Cumulative silica exposure (mg/m3-years)** |  |  |  |  |
| Median (Q1, Q3) | 31.4 (20.3, 50.4) | 18.3 (13.3, 37.0) | 30.1 (18.4, 46.5) | 30.1 (17.7, 50.4) |
| Missing | 3 | 0 | 0 | 3 |
| **Sex** |  |  |  |  |
| Male | 55 (98%) | 7 (100%) | 3 (100%) | 65 (98%) |
| Female | 1 (2%) | 0 (0%) | 0 (0%) | 1 (2%) |
| Missing | 0 | 0 | 0 | 0 |
| **HIV status** |  |  |  |  |
| Negative | 52 (93%) | 5 (71%) | 3 (100%) | 60 (91%) |
| Positive | 4 (7%) | 2 (29%) | 0 (0%) | 6 (9%) |
| Missing | 0 |  | 0 | 0 |
| **Previous TB** |  |  |  |  |
| Yes | 23 (42%) | 2 (29%) | 2 (67%) | 27 (42%) |
| No | 32 (58%) | 5 (71%) | 1 (33%) | 38 (58%) |
| Missing | 1 | 0 | 0 | 1 |
| **Xpert call** |  |  |  |  |
| High | 5 (12%) | 1 (17%) | 1 (50%) | 7 (14%) |
| Medium | 4 (9%) | 1 (17%) | 1 (50%) | 6 (12%) |
| Low | 19 (44%) | 1 (17%) | 0 (0%) | 20 (39%) |
| Very low | 5 (12%) | 2 (33%) | 0 (0%) | 7 (14%) |
| Trace | 10 (23%) | 1 (17%) | 0 (0%) | 11 (22%) |
| Missing | 13 | 1 | 1 | 15 |
| **Meals per day** |  |  |  |  |
| 1 meal | 8 (15%) | 3 (43%) | 0 (0%) | 11 (17%) |
| 2 meals | 40 (73%) | 2 (29%) | 3 (100%) | 45 (69%) |
| 3 meals | 7 (13%) | 2 (29%) | 0 (0%) | 9 (14%) |
| Missing | 1 | 0 | 0 | 1 |
