## Supplement 12 for "The prevalence of tuberculosis among small-scale miners in Tanzania and its association with silica exposure: a cross-sectional study"

### Supplement 12: TB symptoms according to whether participant had No TB, TB and is alive or TB and died

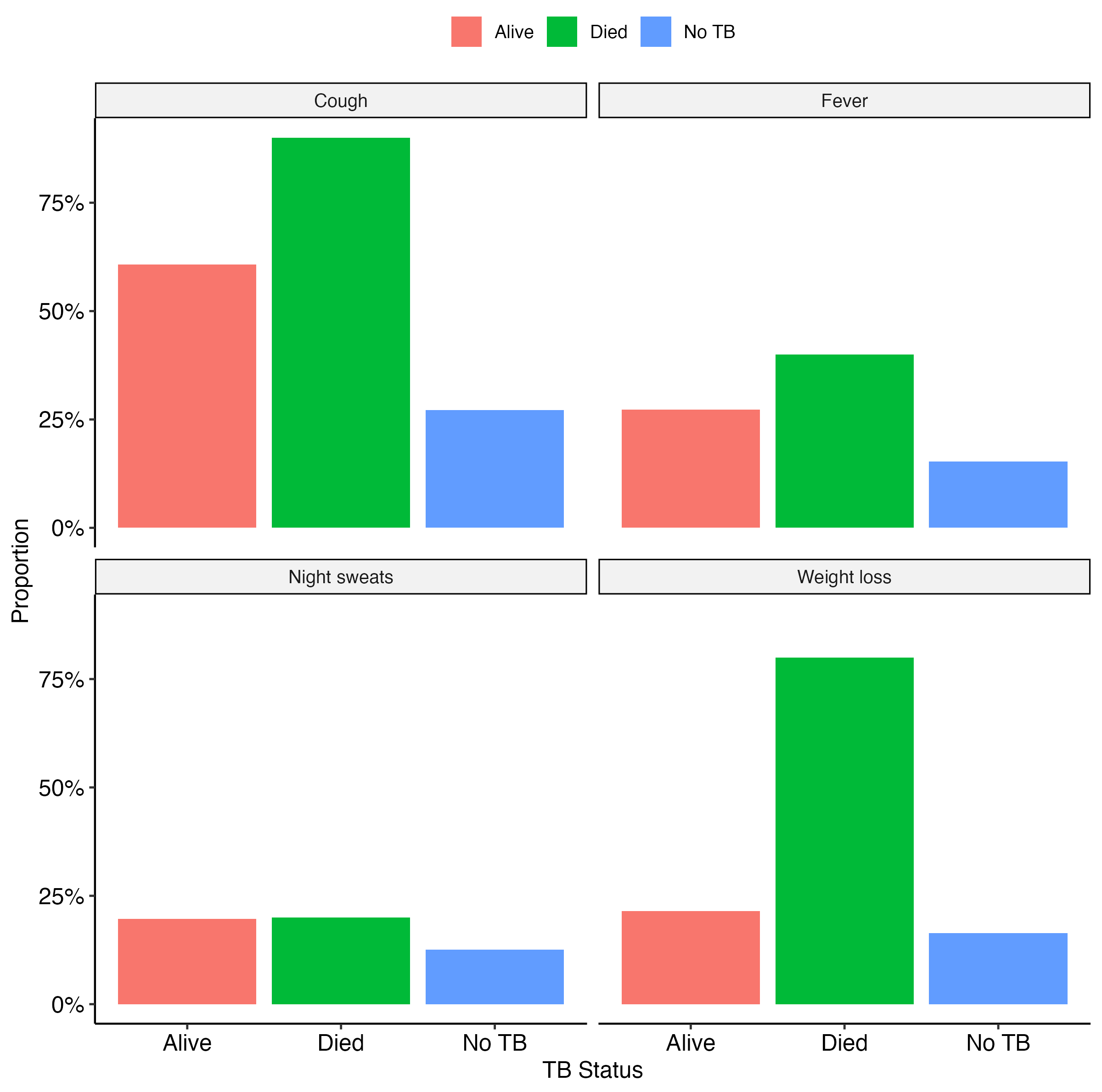

Figure note: Cough refers to cough with a duration of greater than two weeks.
